# Diverging Age-Specific Trends in First-Ever Ischemic Stroke Incidence: Two Decades of the Population-Based Joinville Stroke Registry, Brazil

**DOI:** 10.64898/2026.12.18.26370937

**Authors:** Felipe Ibiapina dos Reis, Vivian Nagel, Carla Heloísa Cabral Moro, Adriana Bastos Conforto, Viviane Flumignan Zétola

## Abstract

**BACKGROUND:** Stroke incidence trends appear less favorable in younger than in older adults in high-income countries, but long-term population-based data on all stroke subtypes from middle-income countries are scarce. We examined age-specific first-ever stroke incidence trends in Joinville, Brazil.

**METHODS:** Using the population-based Joinville Stroke Registry (JOINVASC), with mortality-record linkage, across 9 biennia (2005–2006 and 2010–2025), we identified first-ever ischemic stroke (IS), intracerebral hemorrhage (ICH), and subarachnoid hemorrhage (SAH). Incidence was directly standardized to the 2010 Brazilian census. Poisson models tested whether temporal trends differed between ages 20–44 and ≥45 years (age-group × time interaction), with false discovery rate (FDR) correction. We performed sensitivity analyzes for various cutoff age ranges and biennial intervals.

**RESULTS:** Among 16,445 registered events, 10,190 were first-ever strokes (8,725 IS; 948 ICH; 517 SAH). Crude incidence rose from 78.16 to 108.53 per 100,000 person-years, whereas age-standardized incidence declined from 103.70 to 86.06 (rate ratio, 0.83 [95% CI, 0.76–0.91]). IS trends diverged by age: incidence rate ratio (IRR) per decade, 1.16 (95% CI, 1.00–1.34) at 20–44 years versus 0.92 (95% CI, 0.89–0.96) at ≥45 years (ratio of IRRs, 1.26 [95% CI, 1.08–1.47]; interaction *P*=0.003; FDR *q*=0.011). Standardized IS incidence rose from 8.84 to 14.40 at 20–44 years and fell from 314.44 to 254.26 at ≥45 years. The interaction was attenuated after excluding 2005–2006 (*P*=0.14) and when the younger band was extended to 20–54 years. No age divergence was found for ICH or SAH.

**CONCLUSIONS:** In this Brazilian population, IS incidence increased among adults aged 20–44 years while decreasing among older adults, despite declining overall age-standardized stroke incidence. The divergence depended on the age cutoff and on the earliest surveillance period, supporting continued surveillance and age-targeted prevention in young adults.

## INTRODUCTION

Emerging data reveal age-related disparities despite a substantial decline in the overall age-standardized stroke incidence in recent decades. Younger adults have seen less favorable trends than older adults across population-based and national registries in high-income countries, with rising or stagnating incidence reported in Scandinavia, the United States, and the United Kingdom.^1–6^ This relative divergence between younger and older populations, most pronounced in ischemic stroke (IS), is a more consistent epidemiological feature than absolute linear increases within younger cohorts alone, as demonstrated by a pivotal systematic review and meta-analysis.^1^ Global Burden of Disease (GBD) 2021 analyses confirm that low- and middle-income countries (LMICs) account for >70% of incident strokes and stroke-related deaths among young adults, and global age-standardized IS incidence has increased since 2015. Modeled estimates cannot reliably differentiate first-ever events from recurrent events, nor do they capture granular clinical severity, etiologic subtypes, or acute care delivery.^7^ There is an urgent need for long-term, individual-level population-based surveillance of all subtypes of stroke in LMICs.^2,7^

The analysis of secular trends in stroke incidence and outcomes requires distinguishing true age-specific risk from changes in demographics. In fast-aging middle-income populations, crude event counts and incidence rates may increase while age-standardized rates fall. Furthermore, the age cutoffs used to define young stroke vary widely across studies (<45, 18–49, or 20–54 years), which may significantly impact temporal estimates since adults aged 45–54 years have substantially higher burdens of conventional vascular risk factors than younger adults.^8–10^ In the updated US population-based Greater Cincinnati/Northern Kentucky Stroke Study (1993–2020), the incidence of first-ever IS almost doubled among adults aged 20 to 54 years, while overall stroke incidence decreased at older ages, with increasing prevalence of vascular risk factors and a modest decline in 30-day case fatality.^5^ Similar declines in early case fatality among young and middle-aged adults in high-income settings were reported in a recent meta-analysis; however, it is unclear whether similar declines occur in LMICs and how they relate to baseline neurological severity and expanding reperfusion access.^11^

The Joinville Stroke Registry (JOINVASC) is a community-wide stroke surveillance program established by law in Joinville, Brazil. The program is integrated into a universal public health care system.^12^ Previous JOINVASC studies have reported decreases in overall age-adjusted stroke incidence between 1995 and 2013,^13^ and a 2017 report showed an increase in first-ever stroke incidence in residents aged <45 years between 2005–2006 and 2014–2015, caused by IS rather than intracerebral hemorrhage (ICH).^14^ However, it remains unclear if this unfavorable young-adult IS trend persisted throughout the following decade, incorporating the COVID-19 pandemic and beyond,^15^ when compared with older adults across all three main stroke subtypes (IS, ICH, and subarachnoid hemorrhage [SAH]).

Our main objective was to compare crude and age-standardized incidence of first-ever stroke and its subtypes over 2 decades (2005–2006 and 2010–2025) in Joinville, Brazil, testing age-group-by-time interactions between young adults aged 20–44 versus ≥45 years, and sensitivity analyses using alternative age cutoffs. Secondarily, we characterized changes in clinical profiles, vascular risk factors, admission National Institutes of Health Stroke Scale (NIHSS) severity, IS etiological classification, acute reperfusion accessibility, and 30-day case fatality.

## METHODS

### Data Availability, Reporting Standards, and Ethical Approval

This study is reported in accordance with the Strengthening the Reporting of Observational Studies in Epidemiology (STROBE)^16^ and Reporting of Studies Conducted Using Observational Routinely-Collected Health Data (RECORD)^17^ guidelines (completed checklists, mapped to manuscript line numbers, in the Supplemental Material). Deidentified aggregate tables, age- and sex-specific population denominators, harmonization audit files, and analytic code supporting the findings of this study are available from the corresponding author upon reasonable request, subject to institutional governance and Brazilian data-protection regulations.

The Joinville Stroke Registry (JOINVASC) is an investigator-initiated, citywide surveillance program operating under Municipal Law No. 7,448 (enacted June 12, 2013).^12^ Prospective registry data collection was approved by the local Research Ethics Committee at each participating hospital in Joinville, and written informed consent was obtained from all patients or their legally authorized representatives prior to demographic and clinical interviews. The current epidemiological analysis was performed solely on a completely deidentified registry extract, with no investigator access to protected health information, leading the institutional review boards of the coordinating academic institutions (University of Joinville Region [UNIVILLE] and Federal University of Paraná [UFPR]) to determine that no further ethical oversight or study-specific consent was necessary.

### Study Design, Setting, and Surveillance Windows

We conducted a population-based observational cohort study using the Joinville Stroke Registry (JOINVASC) in Joinville, southern Brazil (area, 1,130 km²; average annual resident population increasing from ≈495,000 in 2005–2006 to ≈660,000 in 2024–2025).^12,14^ All 24-hour public and private municipal hospitals participated, including Hospital Municipal São José (HMSJ), the local comprehensive stroke center. HMSJ is home to the first public stroke unit in Brazil and treats about 80% of citywide stroke admissions. Every hospital had 24-hour computed tomography.^12,15^

Data collection followed World Health Organization 3-step stroke surveillance standards^18,19^ and established criteria for comparable incidence studies.^18^ Step 1 identified hospitalized events via daily prospective screening by dedicated nurses, with weekly adjudication by stroke neurologists and neuroradiologists.^14,15^ Step 2 captured fatal community events through monthly linkage to the Municipal Mortality Information System (Sistema de Informação sobre Mortalidade; International Classification of Diseases, Tenth Revision codes I60–I69, G45, and R99), supplemented by medical-record review and family interviews or home visits for unresolved out-of-hospital deaths.^14^ Step 3 ascertained nonhospitalized mild events through automated electronic notifications from 24-hour emergency clinics and periodic reminders to primary care physicians.^14^

The study examined 9 observed 2-year windows: 2005–2006 and consecutive biennia from 2010–2011 to 2024–2025. Temporary municipal funding expired before full resumption in late 2009, and calendar years 2007–2009 were unobserved. Unreported years were excluded from all analyses. In this report, “2 decades” means the calendar time passed between the first and last biennia observed, rather than uninterrupted annual surveillance.

### Stroke and First-Ever Stroke Definition

Stroke was defined by World Health Organization clinical criteria as rapidly developing focal (or global) cerebral dysfunction lasting >24 hours or leading to death with no apparent nonvascular cause, supported by neuroimaging.^14,18^ Nonresidents of Joinville and patients with traumatic intracranial hemorrhage or hemorrhage secondary to brain tumors were excluded.

First-ever stroke required no documented prior IS, ICH, SAH, or cerebral venous thrombosis (CVT); consistent with prior JOINVASC analyses^14^ and international conventions,^18^ an isolated prior transient ischemic attack (TIA) did not preclude inclusion. Sixty-eight strokes (60 IS and 8 ICH) coded as unknown prior stroke were retained as first-ever events for cohort eligibility only and were excluded in a sensitivity analysis, and 7 records with unresolved prior-event histories were excluded (Supplemental Methods).

### Population Denominators and Direct Age Standardization

Age was defined in completed years at stroke onset. Based on the historical Joinville framework^14^ and contemporary young-stroke studies,^5,8^ the primary adult comparison contrasted ages 20–44 versus ≥45 years, with pediatric stroke (0–19 years) reported separately. Biennial denominators equaled the sum of annual age- and sex-specific Joinville resident populations from the official Brazilian Ministry of Health (DATASUS) and Brazilian Institute of Geography and Statistics (IBGE) municipal population series,^20^ providing population person-years at risk. Crude rates per 100,000 person-years were accompanied by 95% Poisson confidence intervals.

Rates were directly standardized to the 2010 Brazilian national census age distribution across 17 five-year age strata (0–4 through 75–79, and ≥80 years). Within restricted age bands (0–19 [4 strata], 20–44 [5 strata], and ≥45 years [8 strata]), standard weights were renormalized to sum to 1.0. Directly standardized 95% confidence intervals used the Fay–Feuer gamma approximation, which preserves coverage in sparse strata.^21^

### Clinical Variables, Etiologic Classification, and Early Mortality

Recorded variables included sex, age, self-reported race, body mass index (BMI), obesity (BMI ≥30 kg/m²), hypertension, diabetes mellitus, dyslipidemia, current smoking, atrial fibrillation, coronary artery disease, heart failure, reported alcohol abuse, and reported illicit drug use; physical inactivity was systematically recorded from 2010 onward. Proportions used records with interpretable positive or negative entries as denominators, without imputing missing historical fields as absent. Admission neurological severity was assessed via NIHSS median (25th–75th percentiles) and categories 0–5, 6–14, and ≥15.

IS etiology was harmonized using modified Trial of Org 10172 in Acute Stroke Treatment (TOAST) criteria: cardioembolism, large-artery atherosclerosis, small-vessel occlusion, other determined etiology, and undetermined etiology.^22^ Since undetermined stroke involves heterogeneous subcategories,^23^ we disaggregated it into negative diagnostic evaluation (cryptogenic), incomplete evaluation, and ≥2 potential etiologies. Acute reperfusion (intravenous thrombolysis, mechanical thrombectomy, or both) was reported descriptively as treatment access; validated workflow timestamps (door-to-computed tomography, door-to-needle, and door-to-puncture) were available only for 2018–2025 and restricted to exploratory supplemental context.

In-hospital mortality was defined as discharge modified Rankin Scale (mRS) score 6. Thirty-day vital status was ascertained via structured telephone follow-up and mortality-registry linkage^12,14^ and classified with a reproducible hierarchy (Supplemental Methods): in-hospital deaths were classified by their timing (death within 30 days of onset), patients still alive in hospital beyond day 30 were classified as alive, and the remaining patients were classified by the recorded 30-day mRS and then by dated death records. After data review, this adjudication replaced the prespecified mRS-prioritized hierarchy, which had classified every in-hospital death as a 30-day death regardless of timing and had given a recorded 30-day mRS precedence over in-hospital information. Outcomes that remained nonclassifiable (163/10,190 [1.6%]) were excluded from 30-day denominators rather than assumed alive. For 138 post-discharge records in which the recorded 30-day mRS and a dated death disagreed, sensitivity analyses classified vital status by the dated death or excluded these records; results under the original prespecified hierarchy and under date-prioritized classification are also reported.

### Statistical Analysis

Our primary analysis tested whether temporal incidence slopes differed between adults aged 20–44 and ≥45 years using Poisson log-linear regression with a log(person-years) offset, fixed intercepts for 5-year age-by-sex strata, continuous biennial midpoint year, and an age-group × time interaction term. Decade incidence rate ratios (IRRs) with 95% CIs and likelihood-ratio interaction *P* values were calculated, applying Benjamini–Hochberg false-discovery-rate (FDR) correction^24^ across the 4 outcomes (all stroke, IS, ICH, and SAH).

Across all phenotype-by-age strata, we separately evaluated extreme-biennium standardized rate ratios (2024–2025 versus 2005–2006) and 9-biennium trends using age-adjusted quasi-Poisson regression accounting for overdispersion, reporting decade IRRs, annual percentage changes (APCs), and FDR *q* values. Sensitivity analyses evaluated overdispersion-adjusted interaction models, alternative age cutoffs (0–44 versus ≥45 years^14^ and 20–54 versus ≥55 years^5^), and period exclusions omitting 2005–2006 or 2020–2021 (first years of the COVID-19 pandemic). Exploratory analyses excluded the 68 strokes with unknown prior-stroke status, fitted negative binomial models, omitted each biennium in turn, and estimated the IS interaction separately by sex, with a 3-way age group × time × sex likelihood-ratio test. To locate where along the age spectrum the IS trend changed direction, we also estimated exploratory IS trends (IRR per decade) in 6 age bands (20–34, 35–44, 45–54, 55–64, 65–74, and ≥75 years) using quasi-Poisson models with 5-year age-by-sex intercepts.

Clinical characteristics were summarized as *n*/*N* (%) or median [25th–75th percentiles]. Extreme-biennium comparisons used 2-sided Fisher exact and Mann–Whitney *U* tests, while unadjusted biennial trends were assessed with quasi-binomial logistic regression for proportions and Kendall rank correlation with Theil–Sen decade slopes for medians, using table-wise Benjamini–Hochberg FDR correction.

Biennial 30-day case fatality was reported with Wilson 95% CIs. Adjusted 9-biennium trends across phenotype-by-age strata (20–44 and ≥45 years; 20-54 and ≥55 years as sensitivity analysis) used logistic regression adjusted for continuous calendar time, linear and quadratic age, and sex, with sensitivity models omitting 2005–2006 and adding admission NIHSS. Technical details on confidence-interval estimators, overdispersion scaling, zero-baseline exact tests, and APC derivation are provided in the Supplemental Methods. All tests were 2-sided (α=0.05; multiplicity-adjusted significance, FDR *q*<0.05), and analyses were performed using R statistical software (version 4.6.2, R Foundation for Statistical Computing, Vienna, Austria).

## RESULTS

### Study Population and Demographic Shift

Among 16,445 cerebrovascular events registered in JOINVASC across 9 biennia, 4,461 recurrent events and 7 records with unresolved prior-event histories were excluded, leaving 11,977 first-ever cerebrovascular events (Figure 1). Excluding 1,757 TIAs and 30 isolated CVTs yielded 10,190 first-ever strokes: 8,725 IS (85.6%), 948 ICH (9.3%), and 517 SAH (5.1%). Three first-ever IS events lacked valid age (1 in 2014–2015; 2 in 2016–2017) and were retained in all-age totals and crude incidence but excluded from age-stratified and age-standardized analyses. Among 10,187 patients with valid age, 50 (0.5%) were aged 0–19 years, 784 (7.7%) 20–44 years, and 9,353 (91.8%) ≥45 years (Table 1) (IS: 27 [0.3%], 580 [6.6%], and 8,115 [93.0%] of 8,722, respectively). Biennial first-ever stroke counts rose from 774 in 2005–2006 to 1,432 in 2024–2025 alongside marked municipal aging: residents aged ≥45 years expanded from 22.7% of person-years at risk (224,513/990,328) to 33.8% (445,603/1,319,429), whereas those aged 0–19 years fell from 34.1% to 25.4% and 20–44 years from 43.2% to 40.8%.

**Figure 1.**
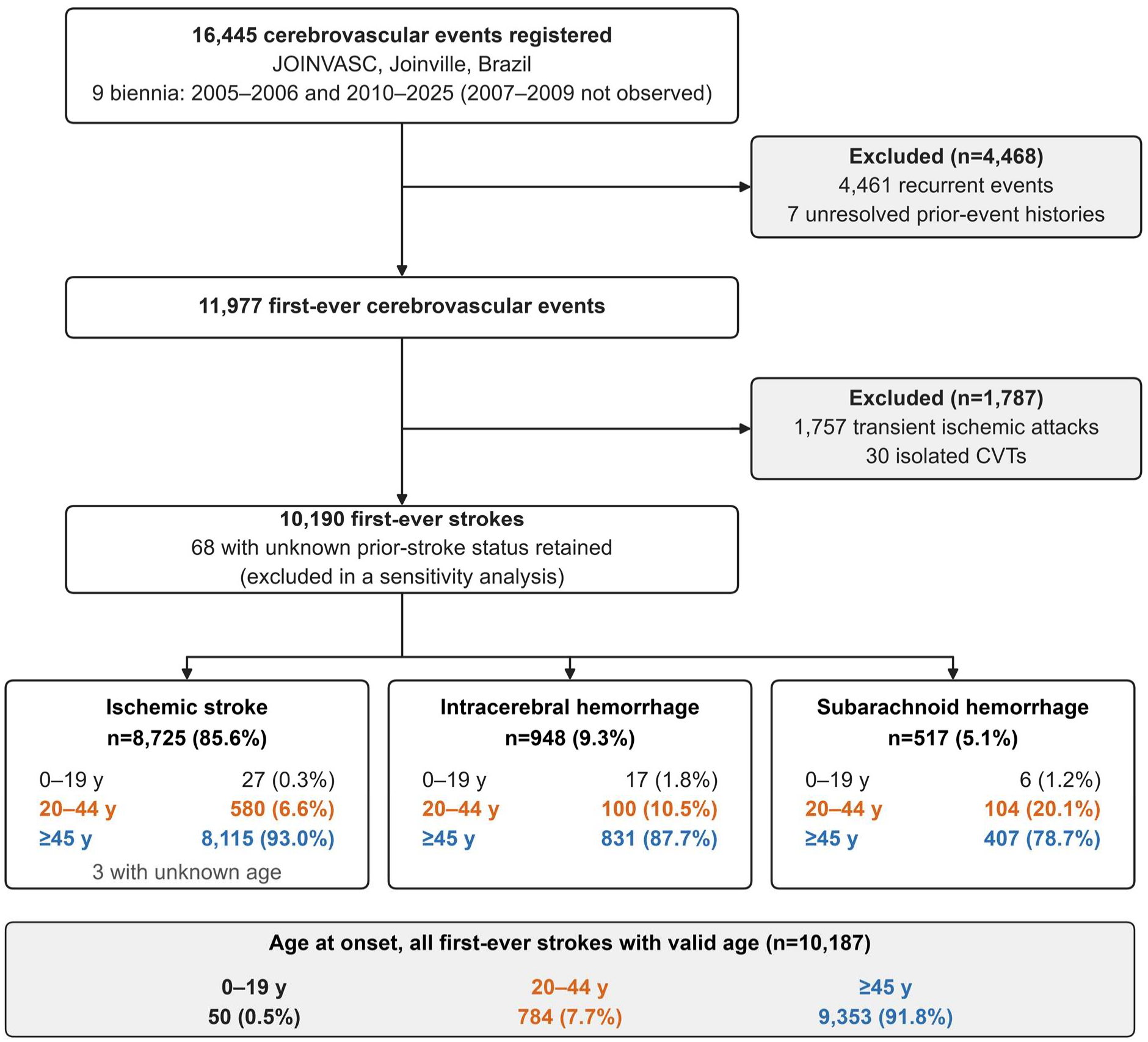
Study Population Selection. Flowchart of first-ever stroke ascertainment in the Joinville Stroke Registry (JOINVASC) across 9 observed biennia (2005–2006 and 2010–2025; calendar years 2007–2009 were not observed and were not imputed). An isolated prior transient ischemic attack (TIA) did not preclude first-ever stroke status; 68 strokes with unknown prior-stroke status (60 IS and 8 ICH) were retained as first-ever events and excluded in a sensitivity analysis. Three ischemic strokes with unknown age were included in crude totals only. Subtype percentages refer to all 10,190 first-ever strokes; age-band percentages refer to strokes with valid age (10,187 overall; 8,722 ischemic strokes). CVT indicates cerebral venous thrombosis; ICH, intracerebral hemorrhage; IS, ischemic stroke; and SAH, subarachnoid hemorrhage.

**Table 1.**
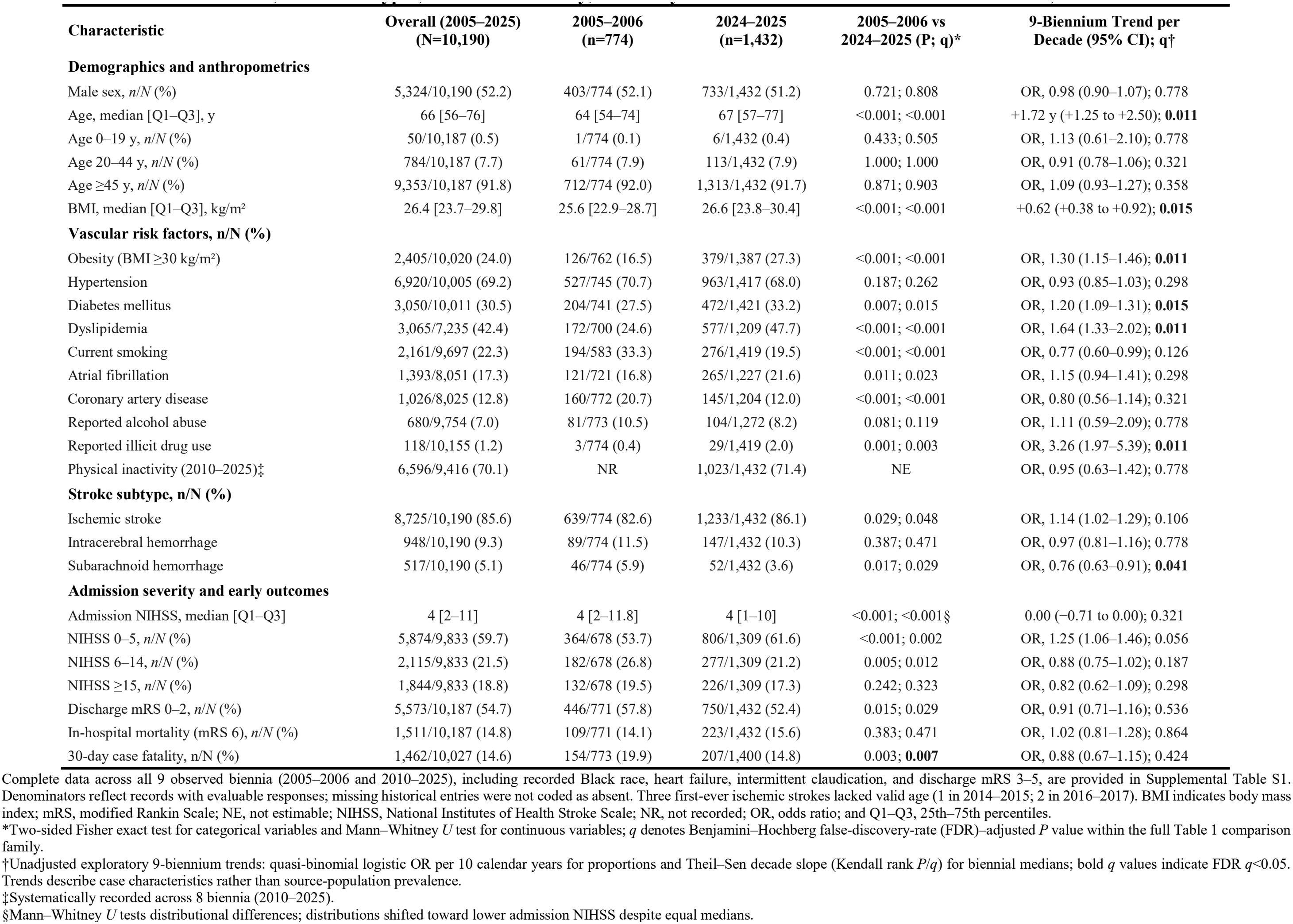
Baseline Characteristics, Stroke Subtypes, Admission Severity, and Early Outcomes in First-Ever Stroke: JOINVASC, 2005–2025.

### Overall Crude Versus Age-Standardized Incidence

Across all ages, crude first-ever stroke incidence increased by 38.9% between extreme biennia, from 78.16 (95% CI, 72.75–83.86) to 108.53 (95% CI, 102.98–114.30) per 100,000 person-years, whereas Brazil 2010 age-standardized incidence declined by 17.0%, from 103.70 (95% CI, 96.38–111.47) to 86.06 (95% CI, 81.63–90.72; extreme-biennium rate ratio, 0.83 [95% CI, 0.76–0.91]; *P*<0.001) (Table 2).

**Table 2.** Crude and Brazil 2010 Age-Standardized First-Ever Stroke Incidence by Subtype and Age Group, Extreme-Biennium Comparisons, Nine-Biennium Trends, and Age-by-Time Interactions.

| **Stroke Subtype<br>and Age Band** | **Total Events<br>(9 Biennia)** | **2005–2006: n; Crude Rate;<br>ASR (95% CI)\*** | **2024–2025: n; Crude Rate;<br>ASR (95% CI)\*** | **Extreme-Biennium<br>ASR Ratio (95% CI); P†** | **9-Biennium Quasi-Poisson<br>IRR/Decade (95% CI); q‡** | **Age × Time Interaction<br>(20–44 vs ≥45 y): P; q§** |
|---|---|---|---|---|---|---|
| **All first-ever strokes** |  |  |  |  |  | **0.0054; 0.0109** |
| All ages | 10,190‖ | 774; 78.16; 103.70 (96.38–111.47) | 1,432; 108.53; 86.06 (81.63–90.72) | 0.83 (0.76–0.91); **<0.001** | 0.93 (0.89–0.96); **<0.001** | — |
| 0–19 y | 50 | 1; 0.30; 0.31 (0.01–1.70) | 6; 1.79; 1.83 (0.67–4.01) | 5.99 (0.72–49.80); 0.098 | 1.64 (0.98–2.73); 0.118 | — |
| 20–44 y | 784 | 61; 14.26; 13.87 (10.61–17.84) | 113; 20.98; 18.94 (15.59–22.88) | 1.37 (1.00–1.87); 0.050 | 1.10 (0.97–1.24); 0.198 | — |
| ≥45 y | 9,353 | 712; 317.13; 367.70 (340.77–396.34) | 1,313; 294.66; 291.96 (276.29–308.31) | 0.79 (0.72–0.87); **<0.001** | 0.91 (0.88–0.95); **<0.001** | — |
| **Ischemic stroke** |  |  |  |  |  | **0.0027; 0.0109** |
| All ages | 8,725‖ | 639; 64.52; 87.47 (80.70–94.70) | 1,233; 93.45; 73.88 (69.79–78.20) | 0.84 (0.77–0.93); **<0.001** | 0.94 (0.90–0.98); **0.006** | — |
| 0–19 y | 27 | 1; 0.30; 0.31 (0.01–1.70) | 3; 0.89; 0.92 (0.19–2.71) | 3.00 (0.31–28.83); 0.342 | 1.17 (0.60–2.28); 0.683 | — |
| 20–44 y | 580 | 39; 9.12; 8.84 (6.29–12.12) | 86; 15.97; 14.40 (11.50–17.89) | **1.63 (1.11–2.38); 0.012** | 1.16 (1.00–1.35); 0.118 | — |
| ≥45 y | 8,115 | 599; 266.80; 314.44 (289.39–341.21) | 1,144; 256.73; 254.26 (239.66–269.55) | 0.81 (0.73–0.89); **<0.001** | 0.92 (0.88–0.96); **<0.001** | — |
| **Intracerebral hemorrhage** |  |  |  |  |  | 0.465; 0.545 |
| All ages | 948 | 89; 8.99; 10.96 (8.76–13.60) | 147; 11.14; 8.98 (7.58–10.62) | 0.82 (0.63–1.07); 0.145 | 0.93 (0.83–1.05); 0.290 | — |
| 0–19 y | 17 | 0; 0.00; 0.00 (0.00–1.13) | 2; 0.60; 0.60 (0.07–2.21) | NE (exact crude *P*=0.248) | 2.20 (0.87–5.54); 0.168 | — |
| 20–44 y | 100 | 12; 2.81; 2.70 (1.40–4.75) | 20; 3.71; 3.39 (2.06–5.35) | 1.25 (0.61–2.57); 0.536 | 1.04 (0.71–1.52); 0.844 | — |
| ≥45 y | 831 | 77; 34.30; 37.02 (29.10–46.66) | 125; 28.05; 27.83 (23.14–33.22) | 0.75 (0.56–1.00); 0.051 | 0.90 (0.80–1.02); 0.171 | — |
| **Subarachnoid hemorrhage** |  |  |  |  |  | 0.545; 0.545 |
| All ages | 517 | 46; 4.64; 5.27 (3.83–7.15) | 52; 3.94; 3.20 (2.38–4.27) | 0.61 (0.41–0.91); **0.015** | 0.79 (0.68–0.92); **0.007** | — |
| 0–19 y | 6 | 0; 0.00; 0.00 (0.00–1.13) | 1; 0.30; 0.32 (0.01–1.78) | NE (exact crude *P*=0.498) | 4.03 (0.70–23.02); 0.171 | — |
| 20–44 y | 104 | 10; 2.34; 2.32 (1.11–4.30) | 7; 1.30; 1.15 (0.46–2.52) | 0.50 (0.19–1.31); 0.156 | 0.85 (0.61–1.19); 0.390 | — |
| ≥45 y | 407 | 36; 16.03; 16.24 (11.30–22.89) | 44; 9.87; 9.87 (7.16–13.31) | 0.61 (0.39–0.95); **0.028** | 0.76 (0.64–0.90); **0.006** | — |

All 16 strata × 9 observed biennia (including exact person-years and crude 95% CIs) are provided in Supplemental Table S2. Biennial population denominators (person-years) were 990,328 (2005–2006) and 1,319,429 (2024–2025) for all ages; 338,026 and 335,315 for 0–19 y; 427,789 and 538,511 for 20–44 y; and 224,513 and 445,603 for ≥45 y. ASR indicates directly age-standardized incidence rate; FDR, false discovery rate; IRR, incidence rate ratio; and NE, not estimable due to zero baseline count.
\*Rates per 100,000 person-years, directly standardized to the 2010 Brazilian census population across 17 five-year age bands (renormalized within restricted age bands; therefore not additive across bands), with Fay–Feuer gamma 95% CIs.
†Ratio of 2024–2025 over 2005–2006 ASRs with delta-method log-normal 95% CIs and 2-sided Wald *P* values (exact conditional crude Poisson *P* when baseline rate=0).
‡Stratum-specific 9-biennium quasi-Poisson log-linear regression adjusted for 5-year age fixed effects, log(person-years) offset, and Pearson overdispersion scaling; Benjamini–Hochberg *q* values control FDR across 16 stratum trend tests (FDR-16).
§Primary 1-degree-of-freedom likelihood-ratio test of age-group (20–44 vs ≥45 y) × continuous calendar time interaction from Poisson models with 5-year age-by-sex baseline intercepts and log(person-years) offset; Benjamini–Hochberg *q* values control FDR across the 4 outcomes (FDR-4). Omitting 2005–2006 attenuated interactions to *P*=0.144 (ischemic stroke) and *P*=0.143 (all stroke).
‖Includes 3 first-ever ischemic strokes of unknown age excluded from age-specific and standardized calculations.

Subtype analyses mirrored this demographic divergence for IS: crude rates rose by 44.8% (64.52 to 93.45 per 100,000 person-years), while age-standardized IS incidence declined by 15.5%, from 87.47 (95% CI, 80.70–94.70) to 73.88 (95% CI, 69.79–78.20; rate ratio, 0.84 [95% CI, 0.77–0.93]; *P*<0.001). Standardized SAH incidence fell by 39.2%, from 5.27 (95% CI, 3.83–7.15) to 3.20 (95% CI, 2.38–4.27; rate ratio, 0.61 [95% CI, 0.41–0.91]; *P*=0.015). Standardized ICH incidence moved from 10.96 (95% CI, 8.76–13.60) to 8.98 (95% CI, 7.58–10.62) without statistically significant change (rate ratio, 0.82 [95% CI, 0.63–1.07]; *P*=0.145).

### Age-Specific Divergence and Sensitivity Analyses

Age-stratified curves revealed opposing adult trends specific to IS (Figure 2; Table 2). Among adults aged 20–44 years, age-standardized IS incidence rose by 62.8%, from 8.84 (95% CI, 6.29– 12.12; *n*=39) in 2005–2006 to 14.40 (95% CI, 11.50–17.89; *n*=86) in 2024–2025 (rate ratio, 1.63 [95% CI, 1.11–2.38]; *P*=0.012; crude rates, 9.12 to 15.97; exact crude *P*=0.004). Conversely, standardized IS incidence at ages ≥45 years declined by 19.1%, from 314.44 (95% CI, 289.39–341.21) to 254.26 (95% CI, 239.66–269.55; rate ratio, 0.81 [95% CI, 0.73–0.89]; *P*<0.001). The primary age-by-sex-adjusted Poisson model confirmed a significant age-group × time interaction for IS (IRR/decade, 1.16 [95% CI, 1.00–1.34] at 20–44 versus 0.92 [95% CI, 0.89–0.96] at ≥45 years; likelihood-ratio *P*=0.0027; FDR *q*=0.0109). The corresponding ratio of decade IRRs (younger/older) was 1.26 (95% CI, 1.08–1.47) in the overdispersion-adjusted verification model (Supplemental Table S4B).

**Figure 2.**
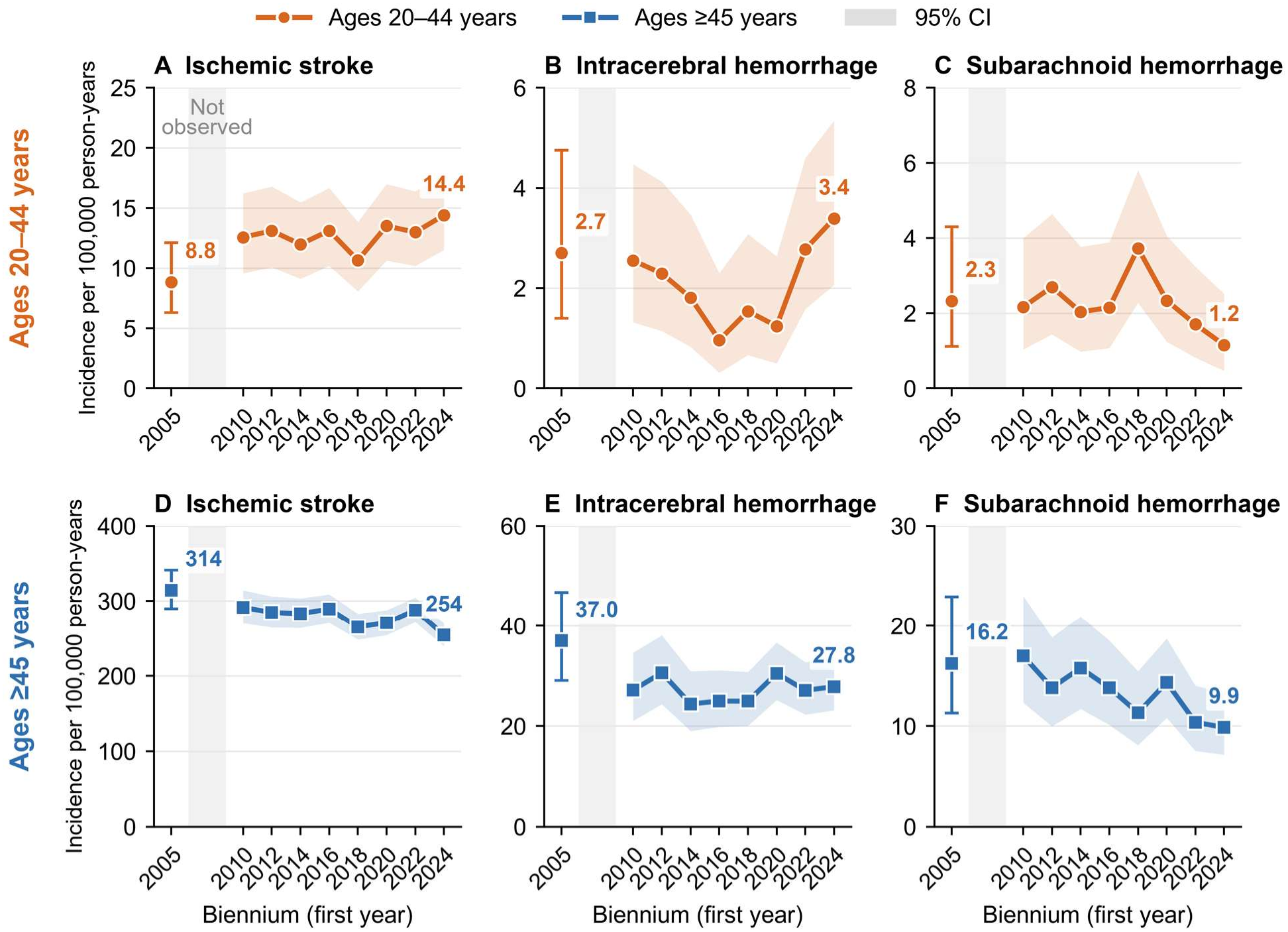
Age-Standardized Incidence of First-Ever Stroke by Subtype and Adult Age Group, 2005–2025. Biennial incidence per 100,000 person-years, directly standardized to the 2010 Brazilian census (weights renormalized within each age band), at ages 20–44 years (A–C; circles) and ≥45 years (D–F; squares) for ischemic stroke (A, D), intracerebral hemorrhage (B, E), and subarachnoid hemorrhage (C, F). Shaded ribbons, and the error bar for 2005–2006, are Fay–Feuer gamma 95% CIs; labeled values are the 2005–2006 and 2024–2025 rates. Each panel has its own linear y-axis starting at zero. The gray band marks unobserved years 2007–2009, across which points are not connected; biennia are labeled by their first year. All-stroke rates and age-group × time interaction tests are reported in Table 2, and crude rates in Supplemental Figure S1.

No age-group × time interaction was established for hemorrhagic subtypes (ICH *P*=0.465, *q*=0.545; SAH *P*=0.545, *q*=0.545). Standardized ICH rates were 2.70 to 3.39 at 20–44 years (rate ratio, 1.25 [95% CI, 0.61–2.57]; *P*=0.536) and 37.02 to 27.83 at ≥45 years (rate ratio, 0.75 [95% CI, 0.56–1.00]; *P*=0.051). Standardized SAH incidence declined in both age bands, reaching significance at ≥45 years (16.24 to 9.87; trend IRR/decade, 0.76 [95% CI, 0.64–0.90]; *q*=0.006) and moving from 2.32 to 1.15 at 20–44 years (*P*=0.156). Pediatric events (0–19 years; *n*=50 total strokes) were too sparse for reliable trend inference (Table 2).

Sensitivity analyses (Supplemental Tables S4A–S4D) highlighted dependence on both age thresholds and the earliest period. For IS, the age × time interaction persisted when expanding the young band to 0–44 years (*P*=0.0022) and when omitting 2020–2021 (*P*=0.0045). Conversely, extending the young-adult definition to 20–54 versus ≥55 years (1,683 versus 7,012 IS cases) attenuated the younger slope toward the null (IRR/decade, 1.02 [95% CI, 0.93–1.12]; *P*=0.695) because crude IS incidence declined at ages 45–54 years (93.87 to 72.87 per 100,000 person-years). Omitting 2005–2006 attenuated the primary 20–44 versus ≥45 years interaction below significance for both IS (*P*=0.144) and all strokes (*P*=0.143), although the direction of the divergence was preserved (IS ratio of IRRs, 1.15 [95% CI, 0.95–1.40]). The IS interaction was not materially changed by excluding the 68 strokes with unknown prior-stroke status (ratio of IRRs, 1.27 [95% CI, 1.09–1.48]; P=0.002), by a negative binomial model (1.26 [95% CI, 1.08–1.47]; P=0.003), or by omitting any single biennium from 2010–2011 onward (P=0.001 to 0.045) (Supplemental Figure S3). In exploratory sex-specific models, the ratio of IRRs was 1.43 (95% CI, 1.15–1.78) in women and 1.11 (95% CI, 0.90–1.38) in men (3-way interaction P=0.11). Across 10-year age bands, IS trends shifted progressively from an increase at 20–34 years (IRR/decade, 1.32 [95% CI, 0.97–1.78]) and 35–44 years (1.10 [95% CI, 0.90–1.35]) to decreases at 45–54 through ≥75 years (0.89 [95% CI, 0.82–0.97] at 65–74 years), with the change in direction between the 35–44 and 45–54 year bands (Supplemental Figure S4).

### Clinical Profiles, Etiologic Classification, and Acute Reperfusion

Across all 10,190 first-ever strokes, 52.2% (5,324/10,190) were men, 2.9% (294/10,188) self-reported Black race, median age was 66 [56–76] years, median BMI was 26.4 [23.7–29.8] kg/m², and median admission NIHSS was 4 [2–11] (Table 1; complete 9-biennium profiles in Supplemental Material). Between 2005–2006 and 2024–2025, median age rose from 64 to 67 years (Theil–Sen slope +1.72 y/decade; *q*=0.011), accompanied by significant increases among affected cases in obesity (16.5% to 27.3%; trend OR/decade, 1.30 [95% CI, 1.15–1.46]; *q*=0.011), diabetes mellitus (27.5% to 33.2%; OR/decade, 1.20 [95% CI, 1.09–1.31]; *q*=0.015), dyslipidemia (24.6% to 47.7%; OR/decade, 1.64 [95% CI, 1.33–2.02]; *q*=0.011), and reported illicit drug use (0.4% to 2.0%; OR/decade, 3.26 [95% CI, 1.97–5.39]; *q*=0.011). Current smoking declined between endpoints (33.3% to 19.5%; Fisher *P*<0.001; trend *q*=0.126), while hypertension remained prevalent throughout (70.7% to 68.0%; overall 69.2%).

First-ever IS (median age, 67 [57–76] years; BMI, 26.5 [23.8–29.8] kg/m²; NIHSS, 4 [2–9]) exhibited parallel shifts in obesity (17.6% to 27.5%; q=0.014), diabetes (30.3% to 34.8%; *q*=0.022), and smoking (31.8% to 18.9%; Fisher *P*<0.001) (Table 3). Admission severity shifted modestly toward milder IS, with median NIHSS declining from 4 [2–9] to 3 [1–8] (*q*=0.016) and NIHSS 0–5 rising from 57.5% (340/591) to 65.5% (745/1,138; *q*=0.016).

**Table 3.** Clinical Profile, Disaggregated TOAST Etiologies, Severity, Acute Reperfusion Access, and Early Outcomes in First-Ever Ischemic Stroke: JOINVASC, 2005–2025.

| **Characteristic** | **Overall (2005–2025)<br>(N=8,725)** | **2005–2006<br>(n=639)** | **2024–2025<br>(n=1,233)** | **2005–2006 vs 2024–2025 (P; q)\*** | **9-Biennium Trend per Decade (95% CI); q†** |
|---|---|---|---|---|---|
| **Demographics and key vascular risk factors** |  |  |  |  |  |
| Male sex, *n*/*N* (%) | 4,591/8,725 (52.6) | 336/639 (52.6) | 624/1,233 (50.6) | 0.435; 0.531 | OR, 0.98 (0.89–1.08); 0.761 |
| Age, median [Q1–Q3], y | 67 [57–76] | 66 [55.5–76] | 68 [58–78] | 0.003; 0.005 | +1.25 y (0.00 to +2.50); **0.016** |
| BMI, median [Q1–Q3], kg/m<sup>2</sup> | 26.5 [23.8–29.8] | 25.7 [23.0–28.7] | 26.7 [23.9–30.4] | <0.001; <0.001 | +0.54 (+0.27 to +0.80); **0.017** |
| Obesity (BMI ≥30 kg/m<sup>2</sup>), *n*/*N* (%) | 2,097/8,614 (24.3) | 111/631 (17.6) | 329/1,197 (27.5) | <0.001; <0.001 | OR, 1.25 (1.12–1.40); **0.014** |
| Hypertension, *n*/*N* (%) | 6,023/8,576 (70.2) | 447/620 (72.1) | 851/1,220 (69.8) | 0.304; 0.405 | OR, 0.95 (0.86–1.06); 0.433 |
| Diabetes mellitus, *n*/*N* (%) | 2,808/8,591 (32.7) | 187/617 (30.3) | 427/1,226 (34.8) | 0.053; 0.082 | OR, 1.17 (1.05–1.29); **0.022** |
| Dyslipidemia, *n*/*N* (%) | 2,784/6,299 (44.2) | 156/589 (26.5) | 511/1,047 (48.8) | <0.001; <0.001 | OR, 1.61 (1.28–2.02); **0.011** |
| Current smoking, *n*/*N* (%) | 1,783/8,299 (21.5) | 150/472 (31.8) | 231/1,220 (18.9) | <0.001; <0.001 | OR, 0.82 (0.62–1.09); 0.235 |
| Atrial fibrillation, *n*/*N* (%) | 1,296/6,855 (18.9) | 111/605 (18.3) | 242/1,054 (23.0) | 0.029; 0.047 | OR, 1.12 (0.93–1.36); 0.317 |
| Reported illicit drug use, *n*/*N* (%) | 81/8,698 (0.9) | 1/639 (0.2) | 23/1,224 (1.9) | <0.001; 0.002 | OR, 4.15 (2.18–7.92); **0.010** |
| **TOAST etiologic subtype, n/N (%)‡** |  |  |  |  |  |
| Cardioembolic | 1,929/8,725 (22.1) | 97/639 (15.2) | 242/1,233 (19.6) | 0.019; 0.032 | OR, 0.90 (0.64–1.26); 0.635 |
| Large-artery atherosclerosis | 1,524/8,725 (17.5) | 155/639 (24.3) | 177/1,233 (14.4) | <0.001; <0.001 | OR, 0.66 (0.53–0.83); **0.016** |
| Small-vessel occlusion | 1,814/8,725 (20.8) | 177/639 (27.7) | 188/1,233 (15.2) | <0.001; <0.001 | OR, 0.72 (0.56–0.91); **0.035** |
| Other determined etiology | 271/8,725 (3.1) | 19/639 (3.0) | 33/1,233 (2.7) | 0.767; 0.831 | OR, 1.08 (0.61–1.89); 0.790 |
| Undetermined etiology (total) | 3,184/8,725 (36.5) | 191/639 (29.9) | 590/1,233 (47.9) | <0.001; <0.001 | OR, 1.81 (1.28–2.58); **0.016** |
| Negative diagnostic evaluation§ | 1,928/3,184 (60.6) | 23/191 (12.0) | 451/590 (76.4) | <0.001; <0.001 | OR, 4.65 (3.08–7.00); **<0.001** |
| Incomplete diagnostic evaluation§ | 1,098/3,184 (34.5) | 168/191 (88.0) | 81/590 (13.7) | <0.001; <0.001 | OR, 0.16 (0.10–0.24); **<0.001** |
| ≥2 potential etiologies§ | 157/3,184 (4.9) | 0/191 (0.0) | 58/590 (9.8) | <0.001; <0.001 | OR, 3.23 (1.62–6.43); **0.016** |
| **Severity, reperfusion access, and early outcomes** |  |  |  |  |  |
| Admission NIHSS, median [Q1–Q3] | 4 [2–9] | 4 [2–9] | 3 [1–8] | <0.001; <0.001 | −1.00 (−1.67 to 0.00); **0.016** |
| NIHSS 0–5, *n*/*N* (%) | 5,322/8,462 (62.9) | 340/591 (57.5) | 745/1,138 (65.5) | 0.001; 0.003 | OR, 1.24 (1.10–1.41); **0.016** |
| NIHSS ≥15, *n*/*N* (%) | 1,271/8,462 (15.0) | 92/591 (15.6) | 156/1,138 (13.7) | 0.311; 0.405 | OR, 0.81 (0.61–1.07); 0.212 |
| Any acute reperfusion, *n*/*N* (%) | 1,063/8,725 (12.2) | 14/639 (2.2) | 260/1,233 (21.1) | <0.001; <0.001 | OR, 2.51 (1.67–3.76); **0.010** |
| IV thrombolysis alone | 760/8,725 (8.7) | 14/639 (2.2) | 150/1,233 (12.2) | <0.001; <0.001 | OR, 1.51 (0.96–2.37); 0.129 |
| Mechanical thrombectomy alone | 222/8,725 (2.5) | 0/639 (0.0) | 93/1,233 (7.5) | <0.001; <0.001 | OR, 24.15 (7.59–76.82); **0.005** |
| IV thrombolysis plus thrombectomy | 81/8,725 (0.9) | 0/639 (0.0) | 17/1,233 (1.4) | 0.001; 0.003 | OR, 5.65 (1.84–17.38); **0.022** |
| Discharge mRS 0–2, *n*/*N* (%) | 5,104/8,722 (58.5) | 385/636 (60.5) | 692/1,233 (56.1) | 0.068; 0.102 | OR, 0.93 (0.72–1.20); 0.638 |
| In-hospital mortality (mRS 6), *n*/*N* (%) | 958/8,722 (11.0) | 60/636 (9.4) | 147/1,233 (11.9) | 0.120; 0.167 | OR, 1.04 (0.80–1.36); 0.790 |
| 30-day case fatality, n/N (%) | 954/8,582 (11.1) | 103/639 (16.1) | 137/1,202 (11.4) | 0.005; **0.009** | OR, 0.86 (0.65–1.14); 0.372 |

Complete 9-biennium ischemic stroke data—including cardioembolism with/without atrial fibrillation, coronary artery disease, heart failure, alcohol abuse, physical inactivity, intermittent claudication, NIHSS 6–14, discharge mRS 3–5, and validated 2018–2025 acute workflow intervals (door-to-CT, door-to-needle, door-to-puncture)—are presented in Supplemental Table S3. Abbreviations as in Table 1; IV indicates intravenous; and TOAST, Trial of Org 10172 in Acute Stroke Treatment.
\*Two-sided Fisher exact or Mann–Whitney *U* tests; *q* denotes Benjamini–Hochberg FDR–adjusted *P* value within the full Table 3 comparison family.
†Unadjusted exploratory 9-biennium trends (quasi-binomial OR/decade or Theil–Sen decade slope); bold *q* values indicate FDR *q*<0.05. Post-admission variables (TOAST subtype and reperfusion) are descriptive clinical indicators, not causal exposures.
‡Three ischemic stroke cases lacked an assignable main TOAST category and were retained in the denominator without imputation. Records with 2 or more potential etiologies were classified as undetermined in all biennia.
§Percentages calculated among the 3,184 undetermined ischemic stroke cases; 1 undetermined record lacked an assigned subcategory and was retained without imputation.

Among 8,725 IS cases (3 without assignable main TOAST subtype), undetermined etiology predominated (3,184 [36.5%]), followed by cardioembolism (1,929 [22.1%]), small-vessel occlusion (1,814 [20.8%]), large-artery atherosclerosis (1,524 [17.5%]), and other determined etiology (271 [3.1%]) (Table 3). Over time, large-artery atherosclerosis (24.3% to 14.4%; OR/decade, 0.66 [95% CI, 0.53–0.83]; q=0.016) and small-vessel occlusion (27.7% to 15.2%; OR/decade, 0.72 [95% CI, 0.56–0.91]; q=0.035) declined, whereas undetermined etiology rose from 29.9% (191/639) to 47.9% (590/1,233; OR/decade, 1.81 [95% CI, 1.28–2.58]; q=0.016). Disaggregating the 3,184 undetermined events (1 lacking subcategory) revealed a major diagnostic transition: negative evaluation rose from 12.0% (23/191) to 76.4% (451/590; q<0.001) and ≥2 potential etiologies from 0.0% to 9.8% (58/590; q=0.016), whereas incomplete evaluation fell from 88.0% (168/191) to 13.7% (81/590; q<0.001). Concurrently, acute reperfusion access in IS increased nearly 10-fold, from 2.2% (14/639) to 21.1% (260/1,233; OR/decade, 2.51 [95% CI, 1.67–3.76]; q=0.010), driven by intravenous thrombolysis alone (2.2% to 12.2%) and mechanical thrombectomy (0.0% to 8.9% alone or combined).

### Early Mortality Trends

In-hospital mortality was 14.8% (1,511/10,187) overall and 11.0% (958/8,722) for IS, with no significant linear trend across biennia (all-stroke unadjusted OR/decade, 1.02 [95% CI, 0.81–1.28]; *q*=0.864). The overall 30-day case fatality was 14.6% (1,462/10,027), ranging between endpoints from 19.9% (154/773) to 14.8% (207/1,400; Fisher P=0.003; q=0.007) and 11.1% (954/8,582) for IS, falling from 16.1% (103/639) to 11.4% (137/1,202; Fisher P=0.005; q=0.009) (Figure 3).

**Figure 3.**
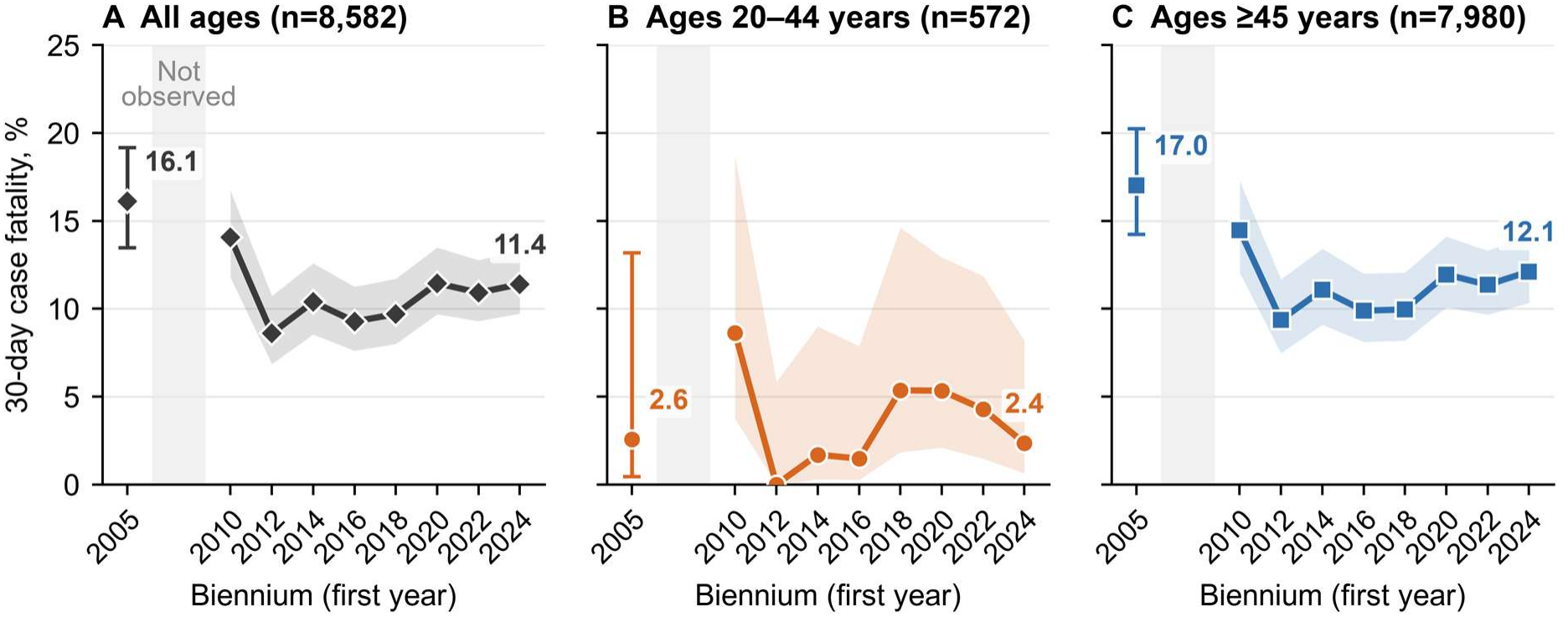
Thirty-Day Case Fatality After First-Ever Ischemic Stroke, 2005–2025. Biennial 30-day case fatality after ischemic stroke at all ages (A; n=8,582 evaluable), ages 20–44 years (B; n=572), and ages ≥45 years (C; n=7,980), using the adjudicated vital-status hierarchy (Supplemental Methods Section S1.4). Shaded ribbons, and the error bar for 2005–2006, are Wilson 95% CIs; labeled values are the 2005–2006 and 2024–2025 percentages. The gray band marks unobserved years 2007–2009; biennia are labeled by their first year. Adjusted trends are reported in Supplemental Table S5, their sensitivity to the vital-status definition in Supplemental Table S6, and hemorrhagic stroke curves in Supplemental Figure S2.

In age- and sex-adjusted 9-biennium logistic models, 30-day case fatality across the full series was lower in later biennia at ages ≥45 years for all strokes (adjusted OR/decade, 0.83 [95% CI, 0.75–0.93]; q=0.003) and IS (adjusted OR/decade, 0.80 [95% CI, 0.70–0.91]; q=0.003). Among older adults with IS, case fatality fell from 17.0% in 2005–2006 and 14.5% in 2010–2011 to between 9.4% and 12.1% from 2012–2013 onward; accordingly, the trend was attenuated when 2005–2006 was omitted (OR/decade, 0.95 [95% CI, 0.81–1.13]; P=0.581) and after adjustment for admission NIHSS (OR/decade, 0.94 [95% CI, 0.81–1.09]; P=0.435). The full-series decline was preserved when the 138 ambiguous post-discharge records were excluded (OR/decade, 0.86 [95% CI, 0.76–0.98]; P=0.028) and under the original mRS-prioritized hierarchy (OR/decade, 0.76 [95% CI, 0.67–0.86]) but not when these records were classified by dated death (OR/decade, 1.01 [95% CI, 0.89–1.15]) (Supplemental Table S6). No significant adjusted temporal trend was established at ages 20–44 years (all-stroke OR/decade, 0.72 [95% CI, 0.48–1.08]; P=0.111; IS OR/decade, 1.03 [95% CI, 0.46–2.31]; P=0.935) or in either adult age band for ICH or SAH (Figure 3; Supplemental Table S5).

## DISCUSSION

First-ever stroke trends were defined by 2 simultaneous divergences in Joinville, Brazil, over 2 decades and 9 observed biennia. First, rapid municipal aging (reflected in an increase of almost 50% in the proportion of the population aged ≥45 years) led to a 38.9% increase in crude stroke incidence, whereas the overall Brazil 2010 age-standardized incidence decreased by 17.0%. Second, despite the overall improvement, age-specific trends diverged, particularly for IS. Standardized incidence increased 62.8% between extreme biennia in adults aged 20–44 years but decreased 19.1% in adults aged ≥45 years, resulting in a significant formal age-group × time interaction (*P*=0.0027; FDR-4 *q*=0.0109). There was no such age divergence for ICH or SAH.

These findings expand on the historic 2017 JOINVASC report by Cabral et al,^14^ which documented increasing first-ever IS incidence among residents aged <45 years (and also <55 years) from 2005–2006 through 2014–2015, by adding a full subsequent decade of surveillance, including SAH in the all-stroke endpoint, and applying an audited event-level first-ever hierarchy. Early-period case counts reviewed are likely to be slightly different from historical extracts (eg, 728 first-ever IS/ICH cases in 2005–2006 versus 704 originally published), reflecting transparent cohort reconstitution rather than a single retrospective error. Overall, our data support the key finding of Scott et al^1^ and OXVASC^3^ in a middle-income context: uniform absolute increases across all populations are less consistent than a less favorable incidence trend in younger compared to older adults, mainly for IS. Comparable relative age differences have been recently reported in England (2018–2024),^4^ Norway (2001–2021),^6^ and the US Greater Cincinnati/Northern Kentucky Stroke Study (GCNKSS, 1993–2020),^5^ whereas GBD 2021 analyses show a global rise of IS incidence in young adults after 2015, particularly in middle and high-middle sociodemographic index regions.^2,7^ In particular, the age interaction was not removed by the exclusion of the 2020–2021 biennium, consistent with our prior demonstration that Joinville’s acute stroke ascertainment and care pathways were largely resilient during the COVID-19 pandemic.^15^

Our sensitivity analyses show the impact of the operational definition of “young stroke” when comparing registries. Although the GCNKSS reported nearly a two-fold increase in IS incidence in adults aged 20–54 years,^5^ extending the JOINVASC younger cutoff from 20–44 to 20–54 years reduced the decade IRR from 1.16 to 1.02 (*P*=0.695) as the crude IS incidence actually decreased in ages 45–54 years (from 93.87 to 72.87 per 100,000 person-years). In middle-income contexts with growing universal primary health care, such as Brazil’s Unified Health System and JOINVASC’s community-wide cardiovascular prevention programs,^12^ adults aged 45–54 years may increasingly be diagnosed by routine hypertension, diabetes, and dyslipidemia screening, whereas younger adults aged 20–44 years are frequently below risk-score treatment levels and outside structured preventive care.^1,8,10^ This indicates that combining the 20–44 and 45–54 age groups into a single young-adult stratum could hide opposite age-group dynamics. Rather than identifying a biologically optimal cutoff, our data show that the choice of age threshold substantially changes the interpretation of temporal trends, which should be considered when comparing registries.

Among incident stroke cases, documented cardiometabolic exposures shifted substantially over 2 decades, with rising obesity, diabetes mellitus, dyslipidemia, and illicit drug use contrasting with declining current smoking (Table 1). These case-level shifts mirror international trends in young and middle-aged stroke cohorts, including the Florida Stroke Registry,^9^ INTERSTROKE,^25^ and corrected GBD analyses identifying high body mass index, high fasting plasma glucose, and environmental exposures as major contributors to rising young-adult IS burden.^26,27^ However, the proportions of risk factors among affected patients cannot be compared to population prevalence or interpreted as causal proof of the incidence divergence; actually, OXVASC showed that young-adult IS increased even in individuals without traditional vascular risk factors while myocardial infarction decreased, suggesting non-traditional, environmental, or unmeasured mechanisms along with premature metabolic disease.^2,3,10^

Evolution of IS etiological classification is also informative. Undetermined TOAST etiology increased from 29.9% to 47.9% as large-artery atherosclerosis and small-vessel occlusion decreased, although the results showed this increase did not reflect worsening diagnostic quality: incomplete evaluations decreased from 88.0% to 13.7%, negative complete evaluations (cryptogenic) increased from 12.0% to 76.4%, and competing etiologies (≥2 causes) increased to 9.8%. This change illustrates the structural limitations of rigid 1993 TOAST rules that classify together patients with thorough negative workups, nonstenotic vulnerable plaques, patent foramen ovale, and overlapping mechanisms under a single “undetermined” umbrella,^23,28^ aligned with Brazilian tertiary-center data on how investigation protocols reshape etiological assignment^29^ and with the rationale behind the recently proposed Ischemic Stroke Phenotyping System 2025 (ISPS25).^28^ Furthermore, the minor trend toward less severe IS presentations (NIHSS 0–5 increasing from 57.5% to 65.5%) suggests that increased availability of neuroimaging and greater sensitivity in diagnosing minor infarcts likely played a role in both increased detection and changing etiological patterns.^1,8^

Early survival outcomes add an important clinical dimension to these incidence trends. Acute IS reperfusion rose by nearly 10-fold (2.2% to 21.1%, with high use of mechanical thrombectomy after 2018), consistent with updated international acute-care standards^30^ and structured stroke-unit care in Joinville,^12^ and adjusted 30-day case fatality among older adults with IS was lower across the full series. This decline was concentrated between 2005–2006 and the early 2010s and was attenuated after adjustment for admission NIHSS, suggesting that the shift toward milder strokes (Table 3) and early-period differences in case ascertainment contributed to it alongside improvements in acute care. Its magnitude also depended on how 138 post-discharge records with conflicting sources were classified. By contrast, although high-income syntheses^11^ and GCNKSS^5^ reported decreasing 30-day case fatality in younger adults, largely due to hemorrhagic strokes in GCNKSS, no statistically significant linear reduction was established at ages 20–44 years or for ICH and SAH in JOINVASC. For young adults, low absolute counts of death reduce statistical power and mask significant long-term nonmotor disability and risk of recurrence beyond 30-day survival.^31,32^ For ICH and SAH, persistently high 30-day case fatality (approximately 30%–37% across adult age groups; Supplemental Table S-M4) highlights an urgent priority for acute hemorrhagic stroke care. Finally, because reperfusion was analyzed descriptively, these observational case-fatality trends should not be interpreted as direct causal treatment effects.

Strengths of the present study include law-mandated WHO 3-step population-based surveillance over 2 decades in a middle-income country (>10.5 million cumulative person-years) with strict separation of first-ever from recurrent events, simultaneous assessment of IS, ICH, and SAH, direct national age standardization, and formal age-by-time interaction modeling with explicit multiplicity control. However, several limitations should temper interpretation. Data collection covered 9 discrete biennia, with calendar years 2007–2009 unobserved, and the main age × time interaction lost statistical significance when the earliest window was omitted (ratio of IRRs, 1.15 [95% CI, 0.95–1.40]). We cannot rule out the possibility that lower ascertainment in the early period, due to the availability of neuroimaging, detection of mild strokes, and diagnostic completeness in 2005–2006, contributed to the divergence, even though its direction was preserved. Historical changes in registry instruments and variable completeness (especially variables not collected in 2005–2006, such as physical inactivity) limit comparisons of some risk factors across eras, and the lack of linked municipal risk-factor surveillance precludes estimation of population-attributable fractions. Explicit adjudication conventions introduce small classification uncertainty: 7 records with unresolved histories were excluded, 68 strokes with unknown prior-stroke status were retained as first-ever events (excluding them did not change the IS interaction), and 3 IS events of unknown age contributed only to crude totals. Sex-specific interaction estimates were exploratory and imprecise, and race was recorded with limited granularity, precluding race-specific incidence estimates. Thirty-day vital status required adjudication: the prespecified mRS-prioritized hierarchy was refined after data review to time in-hospital deaths, and 138 post-discharge records (1.4%) with discordant sources could not be resolved objectively; case-fatality estimates depended on how these were classified. Finally, external validity is limited. Joinville implemented the first public stroke unit in Brazil in 1997 and has a long-standing, internationally recognized community stroke program,^12^ so its ascertainment and care may not represent the broader Brazilian setting, where access to stroke diagnosis and treatment remains highly heterogeneous.^33,34^

## CONCLUSIONS

In Joinville, Brazil, population-based surveillance spanning 2 decades showed a decline in overall age-standardized first-ever stroke incidence, whereas crude rates increased with population aging. Age-standardized IS incidence followed opposite age-specific trajectories: (1) increasing at ages 20–44 years and (2) declining at ≥45 years, with no comparable divergence for ICH or SAH; this divergence depended on the age cutoff used to define young adults and on the earliest surveillance period. Thirty-day case fatality after IS declined among older adults over the full period, mainly early in the series, whereas case fatality after hemorrhagic stroke remained high. These findings support continued surveillance, age-targeted primary prevention in young adults, and improved acute care for hemorrhagic stroke.

## Data Availability

Deidentified aggregate tables, age- and sex-specific population denominators, harmonization audit files, and analytic code supporting the findings of this study are available from the corresponding author upon reasonable request, subject to institutional governance and Brazilian data-protection regulations.

## ARTICLE INFORMATION

## Acknowledgments

We thank the patients, families, research nurses, neurologists, neuroradiologists, and municipal health staff who have sustained the Joinville Stroke Registry (JOINVASC) over 2 decades. We especially thank UNIVILLE, CAPES, and UFPR for their support. During manuscript preparation, the authors used Claude (Opus 5.5; Anthropic) for English-language and academic-style editing, formatting of tables to journal specifications, and drafting of the Graphic Abstract schematic. All original data and outputs were reviewed by the authors. The tool did not generate, add, remove, or alter study data. The authors reviewed and edited all AI-assisted content and take full responsibility for the content of the publication.

## Author Contributions and Data-Access Responsibility

The corresponding author, Felipe Ibiapina dos Reis, had full access to all data in the study, takes responsibility for data integrity and the accuracy of the data analysis, and had final responsibility for the decision to submit for publication. The first author drafted the initial manuscript, and all coauthors contributed to data interpretation and critical revision of the manuscript for important intellectual content and approved the final version for submission.

## SUPPLEMENTAL MATERIAL

- **Supplemental Methods:** Detailed IBGE municipal denominator derivation, 2010 Brazilian census 17-stratum age weights (with renormalization rules), adjudicated 30-day vital-status classification algorithm, and variable harmonization map across registry instruments.
- **Supplemental Table S1:** Complete 9-biennium baseline clinical profile for all first-ever strokes (*N*=10,190; full audited Table 1).
- **Supplemental Table S2:** Complete 16-stratum × 9-biennium crude and Brazil 2010 age-standardized first-ever stroke incidence rates with exact person-years and 95% confidence intervals.
- **Supplemental Table S3:** Complete 9-biennium clinical profile, TOAST subcategories, acute reperfusion therapies, and 2018–2025 validated acute workflow intervals (door-to-CT, door-to-needle, door-to-puncture) for first-ever ischemic stroke (*N*=8,725).
- **Supplemental Table S4:** Sensitivity analyses for age-by-time incidence interactions (including ratios of incidence rate ratios; quasi-Poisson dispersion adjustment; 0–44 vs ≥45 years; 20–54 vs ≥55 years; omitting 2005–2006; omitting 2020–2021; exclusion of strokes with unknown prior-stroke status; negative binomial, leave-one-biennium-out, and sex-specific models).
- **Supplemental Table S5:** Adjusted 9-biennium 30-day case fatality models across all 8 adult phenotype-by-age strata, including prespecified sensitivity models.
- Supplemental Table S6: Sensitivity of adjusted 30-day case-fatality trends to the vital-status definition (adjudicated primary definition, alternative handling of ambiguous records, original mRS-prioritized hierarchy, and date-prioritized classification).
- **Supplemental Figure S1:** Crude first-ever stroke incidence trajectories across all 9 biennia by stroke subtype and age band.
- **Supplemental Figure S2:** Thirty-day case fatality trajectories (adjudicated vital status, Wilson 95% confidence intervals) for intracerebral hemorrhage and subarachnoid hemorrhage at ages 20–44 and ≥45 years.
- Supplemental Figure S3: Age-group × time interaction in first-ever stroke incidence (ratio of incidence rate ratios per decade, younger versus older adults) across primary models and sensitivity analyses.
- Supplemental Figure S4: Ischemic stroke incidence rate ratios per decade by 10-year age band, using all 9 biennia and omitting 2005–2006.
- **Supplemental Checklist:** Completed STROBE and RECORD observational reporting checklists.

## NON-STANDARD ABBREVIATIONS AND ACRONYMS

APC: annual percentage change
ISPS25: Ischemic Stroke Phenotyping System 2025
ASR: age-standardized incidence rate
JOINVASC: Joinville Stroke Registry
BMI: body mass index
LMIC: low- and middle-income country
CVT: cerebral venous thrombosis
mRS: modified Rankin Scale
FDR: false discovery rate
NIHSS: National Institutes of Health Stroke Scale
GBD: Global Burden of Disease
OXVASC: Oxford Vascular Study
GCNKSS: Greater Cincinnati/Northern Kentucky Stroke Study
IBGE: Brazilian Institute of Geography and Statistics (*Instituto Brasileiro de Geografia e Estatística*)
RECORD: Reporting of Studies Conducted Using Observational Routinely-Collected Health Data
SAH: subarachnoid hemorrhage
ICH: intracerebral hemorrhage
STROBE: Strengthening the Reporting of Observational Studies in Epidemiology
IRR: incidence rate ratio
TIA: transient ischemic attack
IS: ischemic stroke
TOAST: Trial of Org 10172 in Acute Stroke Treatment

